# Interpretable Detection of Fronto-Central N1 Candidates: A Biomechanically Anchored EEG Band-Power Framework for Sway-Referenced Stance

**DOI:** 10.64898/2026.12.17.26370814

**Authors:** Matheus B. L. Valenca, Komal K. Kukkar, Pranav J. Parikh

## Abstract

Sway-referenced stance (SRT) induces intermittent postural instabilities during continuous balance control. When electroencephalography (EEG) is aligned to biomechanically meaningful anchors derived from center-of-pressure (COP) dynamics, these instabilities evoke a fronto-central negative potential (N1) and systematic oscillatory modulations. Single-episode detection in continuous recordings remains difficult because instabilities are not externally triggered, event counts vary widely across individuals, and baseline spectral structure differs across populations. We present an interpretable and leakage-resistant evaluation framework for subject-general detection of N1 candidates. Using an identical paradigm and processing pipeline, we analyzed three datasets acquired during SRT: 14 stroke participants (BPS), 14 healthy controls (BHS), and their pooled combination (ALL). Candidate instability events were defined using COP velocity, and the EEG was epoched around each event. Features were compact and physiologically motivated. The framework achieved robust performance in healthy adults (AUC = 0.770, AP= 0.35, *p* < 0.001) and significant, though modest, results in stroke participants (AUC = 0.63, AP= 0.21, *p* = 0.018). SHAP analysis revealed a physiological divergence: healthy controls relied on fronto-central gamma and parietal theta, while the stroke cohort showed a shift toward alpha and delta power, suggesting distinct neural mechanisms.

## I Introduction

Upright stance relies on adaptive sensorimotor integration and continuous sensory reweighting to stabilize the body under changing cue reliability (Peterka, 2002; Horak and Macpherson, 1996). Balance instabilities are marked by a large negative potential (N1) in the brain, suggesting higher-order processing that precedes functional postural responses (Goel et al., 2019, 2022). Identification of this cortical marker of an imminent fall can be helpful in populations at high risk of falling such as stroke survivors to produce corrective neuromuscular responses early on through intrinsic mechanisms and/or to produce corrective response through a body-worn exoskeleton. A multi-modal approach combining Computerized Dynamic Posturography (CDP) and electroencephalography (EEG) provides a framework to probe these mechanisms by selectively degrading specific sensory channels while simultaneously recording force-plate biomechanics and EEG (Monsell et al., 1997).

In sway-referenced stance (SRT), the support surface rotates proportionally to anterior–posterior sway, causing proprioceptive information to be less reliable and transforming balance into a continuous control problem characterized by intermittent, self-generated instabilities (Goel et al., 2019, 2022; Kukkar et al., 2024; Magruder et al., 2024). Unlike discrete perturbation paradigms, SRT does not impose externally timed events. Instead, instability episodes emerge internally as the body transitions between quasi-stable operating points, complicating conventional event-related EEG analysis for N1 detection.

Force-plate biomechanics offer an objective solution to this N1 detection problem. Peaks and zero crossings in COP velocity (COP_vel_) correspond to transitions between destabilizing and corrective phases of stance and can serve as biomechanically meaningful anchors for neural alignment (Masani et al., 2003; Quijoux et al., 2021; Goel et al., 2019, 2022). Naturally occurring instabilities evoke a fronto-central negative potential (N1) together with systematic oscillatory modulations in canonical frequency bands (Sipp et al., 2013; Peterson and Ferris, 2018; Edwards et al., 2018).

Despite these advances, scalable single-event detection of the N1 event in continuous SRT, especially in a pathological system, remains challenging. Ground truth labels for N1 occurrence may not be available, positives are rare by construction, and temporally adjacent events share strong subject-specific structure, such that naive event-wise splits can severely inflate apparent performance through leakage (Lotte et al., 2018; Bigdely-Shamlo et al., 2015). These challenges are amplified under clinical heterogeneity (e.g., post-stroke), where baseline spectral organization and control strategies vary widely across individuals (Luu et al., 2016; Manor et al., 2018; Artoni et al., 2017).

Here, we propose an interpretable, leakage-resistant framework to evaluate subject-independent detection of fronto-central N1 events in continuous SRT in stroke participants. Using compact, physiologically motivated sensor-space band-power features and nested leave-one-subject-out (LOSO) evaluation, we quantified how subject-independent decoding performance varies across neurotypical, post-stroke, and pooled cohorts, who performed the balance task under an identical experimental protocol.

## II Methods

The experimental protocol and the multi-modal signal alignment procedure are illustrated in Fig. 1. We analyzed EEG and COP data from a sway-referenced stance (SRT) paradigm (Goel et al., 2019). As shown in Fig. 1B-C, candidate instability events were defined using biomechanical anchors, where the point of movement inversion in the COP position corresponds to a zero-crossing in the velocity signal. This physical anchor serves as the temporal reference (*t* = 0) for alignment. As illustrated in Fig. 1D, the fronto-central N1 potential is a neural marker that typically emerges approximately 160 ms prior to this biomechanical zero-crossing, reflecting the cortical response preceding the initial functional response to correct the balance.

**Figure 1:**
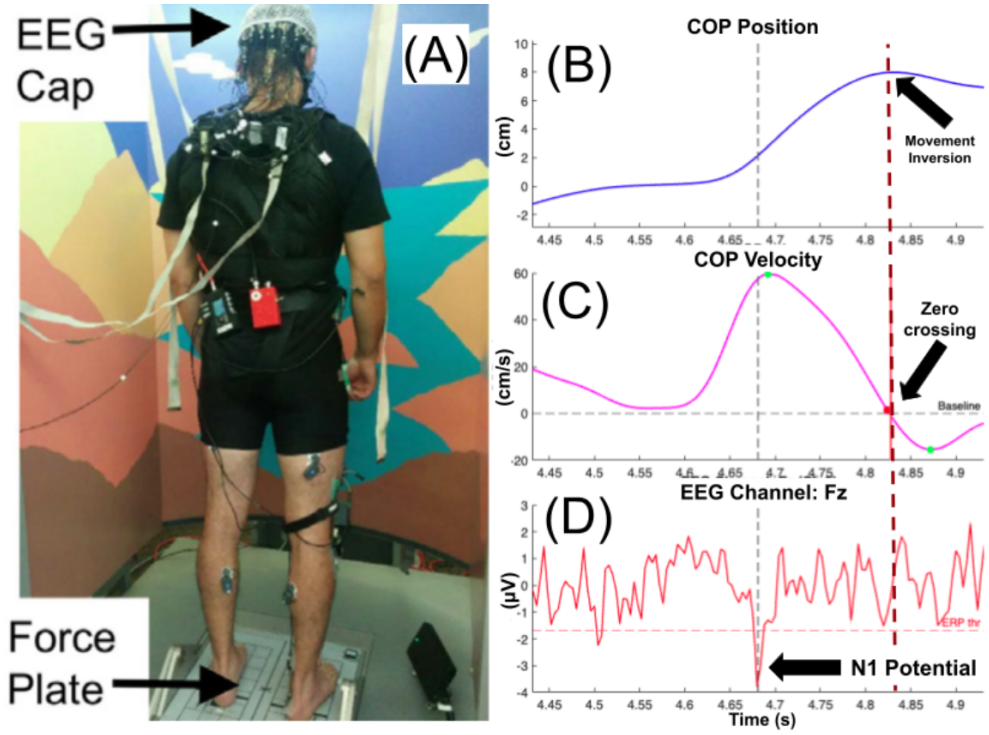
Framework for biomechanically-anchored event detection. (A) Experimental setup for sway-referenced stance (SRT), adapted from (Goel et al., 2019). (B) Center of Pressure (COP) position time-series, with the movement inversion point marked as the critical instability marker. (C) COP velocity signal aligned to the same temporal window, where the movement inversion in (B) corresponds to the zero-crossing point. (D) Time-domain EEG signal at the Fz electrode, showing the characteristic fronto-central N1 potential occurring approximately 160 ms before the biomechanical zero-crossing anchor.

### A Participants and datasets

We analyzed three datasets acquired under the same SRT paradigm and processed with a single pipeline: neurotypical adults (n = 14; age: 58.78 ± 5.29 years, mean ± SD), chronic post-stroke adults (n = 14; age: 61.93 ± 8.97 years), and the pooled dataset (ALL, *n* = 28). All participants provided written informed consent; procedures were IRB-approved and adhered to the Declaration of Helsinki.

### B Paradigm, signals, and preprocessing (summary)

Balance was assessed on a Computerized Dynamic Posturography system under sway-referenced stance, as done in our previous studies (Goel et al., 2018, 2022; Kukkar et al., 2024; Dadfar et al., 2025). Participants completed nine 20-s sway-referenced stance trials with eyes closed under varying sagittal-plane support-surface gains. Force-plate signals were used to compute COP position and anterior–posterior COP_vel_. EEG was recorded with a 64-channel system (Brain Products). Preprocessing was performed in EEGLAB using a standardized pipeline previously used in SRT–EEG studies (Delorme and Makeig, 2004; Goel et al., 2019; Kukkar et al., 2024), including resampling, robust referencing, automated artifact attenuation (including ICA-based rejection), and sensor-space reconstruction. Cleaned sensor-space EEG was exported for event-level feature extraction and decoding.

### C Biomechanical event definition and temporal anchoring

Candidate events were defined from COP_vel_. For each trial, baseline COP_vel_ variability was estimated from the first 5 s, and a threshold of 3× baseline SD identified local maxima. For each maximum, the subsequent COP_vel_ zero-crossing was selected as the anchor time *t*_0_ (Goel et al., 2019, 2022). A minimum inter-event separation of 0.30 s avoided multiple detections within the same corrective episode.

### D Event-locked EEG features

EEG was epoched in [−0.35, +0.35] s around *t*_0_. A conservative N1 proxy was defined as the minimum Fz amplitude in [−250, −100] ms. Spectral features were computed using Welch power (Welch, 1967) in canonical bands (delta, theta, alpha, beta, low gamma) at Fz and Pz. Features were compact and physiologically motivated: (i) log ratios (e.g., log(*θ/α*), log(*β/α*)), (ii) anterior–posterior contrasts (Fz−Pz), and (iii) relative band power. Features were z-normalized within subject; imputation was fit on training data only within each fold to avoid leakage.

### E Weak labeling and evaluation

We used a within-subject rank-based rule to define N1 *candidates*: for each subject, the most negative fraction *q* of events (by the Fz N1 proxy) was labeled positive (*y* = 1), constrained to 2–8 positives per subject (primary *q* = 0.15).The use of a relative threshold q ensured that the most significant events related to an individual’s brain activity are selected. This weak-labeling strategy does not claim physiological ground truth. Instead, it operationalizes event prioritization in continuous balance tasks lacking externally triggered instability markers, where COP dynamics remain the biomechanical reference standard for instability detection.

Probabilistic classifiers were trained and evaluated using nested LOSO cross-validation to ensure strictly subject-general performance estimates (Cawley and Talbot, 2010; Lotte et al., 2018). Performance was summarized using ROC-AUC and PR-AUC (average precision), with emphasis on PR-AUC as the more operationally relevant metric under severe class imbalance (Davis and Goadrich, 2006; Saito and Rehmsmeier, 2015). Reliability was assessed using Brier score and expected calibration error (ECE) (Brier, 1950; Guo et al., 2017), and distributional separation using the Kolmogorov–Smirnov statistic (KS) (Massey, 1951).

The classification pipeline utilized an XGBoost model optimized within the inner LOSO loop through Bayesian hyperparameter optimization. The final feature space (*d* = 30) comprised spectral descriptors across 5 frequency bands from 2 scalp electrodes (Fz and Pz), ensuring a robust trade-off between complexity and subject-generalization.

### F Statistical Validation and Interpretability

To ensure interpretability, we computed SHapley Additive exPlanations (SHAP) for the final models, quantifying the global contribution of each feature to the N1-candidate probability (Lundberg et al., 2020). Statistical significance was assessed via 5,000 permutations by shuffling labels within each subject. Additionally, 95% confidence intervals (CI) were estimated using a 2,000-iteration bootstrap procedure, resampling subjects with replacement to account for inter-subject variability.

## III Results

### A Decoding Results

Under nested LOSO, the healthy cohort achieved the highest subject-general decoding (*AUC* = 0.770; *AP* = 0.354). Performance remained above chance (*p* < 0.05) for stroke (*AUC* = 0.630; *AP* = 0.207) and pooled (*AUC* = 0.711) datasets (Table 1). The stroke group showed lower margins and higher Brier scores, reflecting increased neural heterogeneity and reduced predictive confidence.

**Table 1:** Main Results: Performance and Reliability Metrics at *q* = 0.15.

| Dataset | AUC [95% CI] | AP [*p*-val] | Brier ↓ | KS ↑ |
|---|---|---|---|---|
| Healthy | 0.77 [0.70, 0.83] | 0.35 [<.001] | 0.20 | 0.44 |
| Stroke | 0.63 [0.55, 0.70] | 0.21 [0.018] | 0.26 | 0.24 |
| ALL | 0.71 [0.66, 0.75] | 0.31 [<.001] | 0.22 | 0.34 |

### B ROC and Precision–Recall Characteristics

Fig. 2 illustrates the ROC and PR characteristics. While ROC curves (top row) demonstrate that ranking ability is partially preserved even in the stroke cohort, PR curves (bottom row) reveal a substantial impact of false-positive burden. In the stroke group, the drop in Average Precision (AP) confirms that increased signal-to-noise ratio and inter-subject variability pose significant challenges for practical, high-precision thresholding in clinical populations (Saito and Rehmsmeier, 2015).

**Figure 2:**
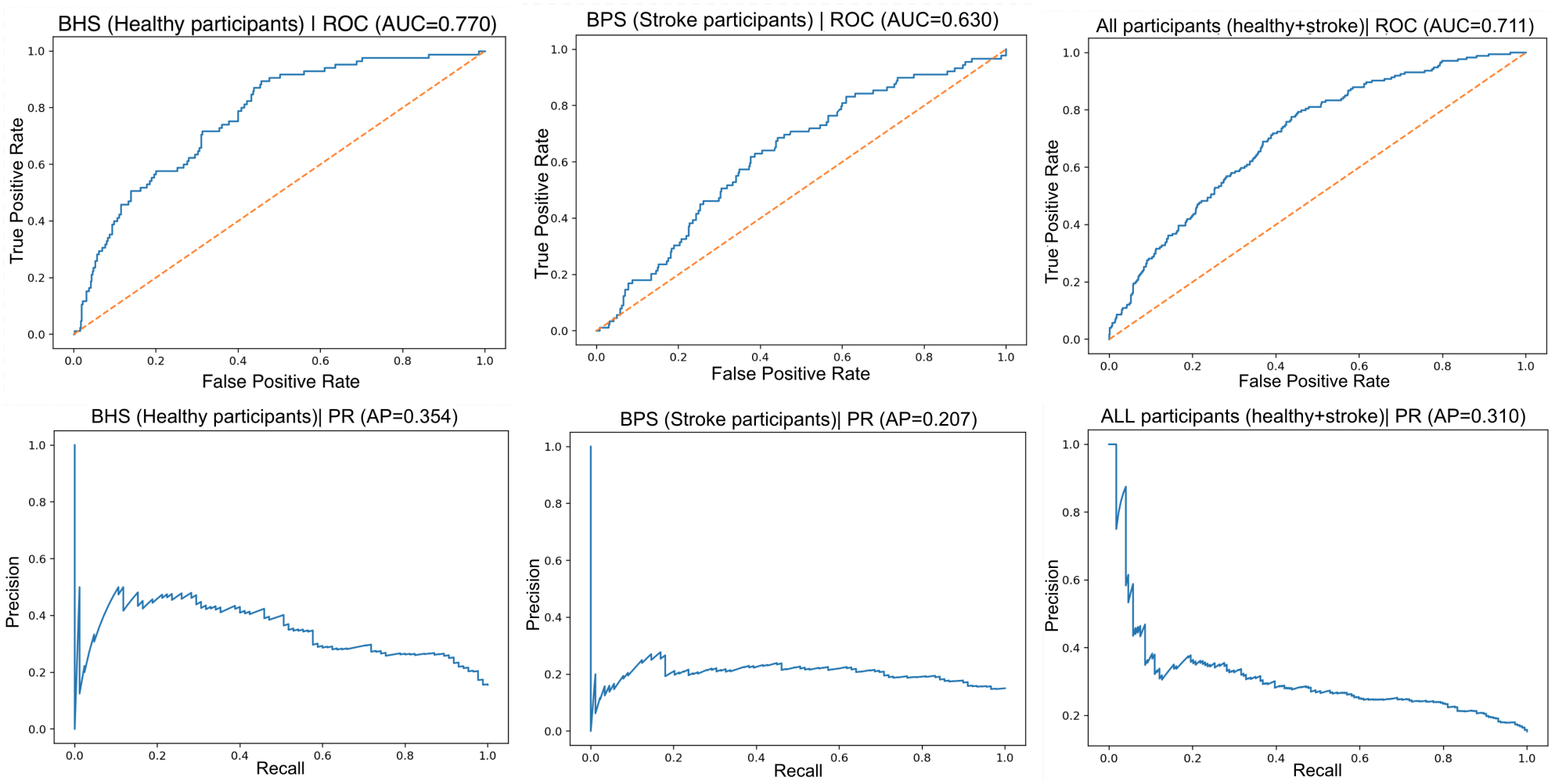
ROC (top) and precision–recall (bottom) curves under nested LOSO evaluation for Healthy, Stroke, and ALL datasets.

### C Interpretability via SHAP Analysis

To demystify the models, we employed SHAP to rank feature importance (Fig. 3). For the healthy participants (Fig. 3a), the top discriminative features were the gamma power in Fz and theta power in Pz, suggesting that neurotypical responses are driven by fast sensorimotor integration and error-monitoring.

**Figure 3:**
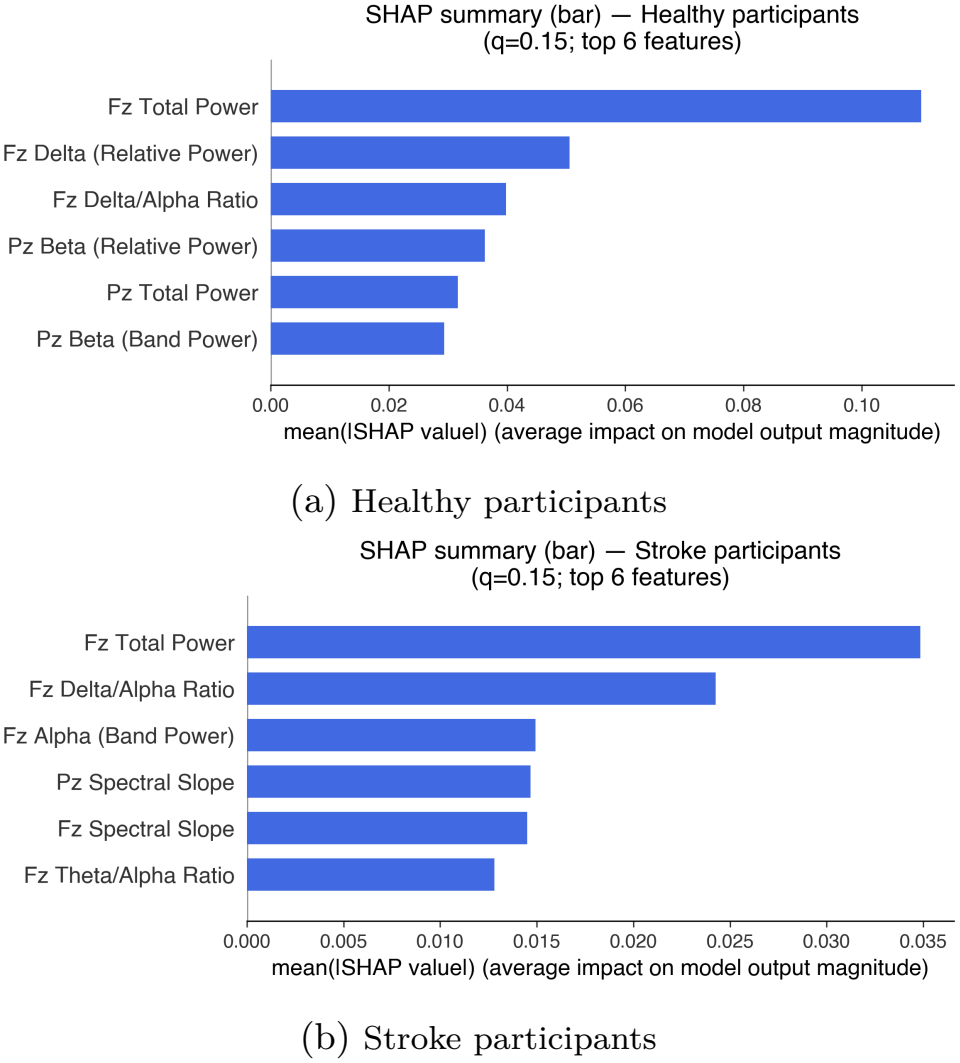
Global feature importance (mean |*SHAP*|). Note the shift from high-frequency features in healthy controls to lower-frequency modulations in stroke participants.

In contrast, the model for stroke participants (Fig. 3b) relied predominantly on alpha and delta power in Fz. This spectral shift indicates a physiological divergence, where stroke-affected brains may engage slower, compensatory pathways during postural instability.

### D Probability Reliability and Score-Space Separation

Consistent with Table 1, the separation between candidate and non-candidate score distributions (KS statistic) was substantially lower in stroke participants (0.24) than in healthy controls (0.44). This overlap explains the degradation in precision despite preserved ranking ability.

### E Sensitivity to Labeling Prevalence

Sensitivity analyses across *q* ∈ {0.10, 0.15, 0.20} confirmed that the observed trends are robust. The relative performance ordering (Healthy > ALL > Stroke) and the importance of spectral features remained stable, ensuring that conclusions are not artifactual to the specific choice of the labeling threshold *q*.

## IV Discussion

We developed a leakage-resistant evaluation framework for subject-general detection of candidate instability-related fronto-central N1 events during continuous sway-referenced stance using biomechanically anchored EEG features and nested LOSO evaluation. The results demonstrate that significant discriminative structure can be recovered from compact EEG features when event timing is defined biomechanically (via COP velocity). Importantly, as per the combined interpretation of Table 1 and Fig. 2, subject heterogeneity primarily degrades model calibration and class separation, rather than eliminating the discriminative signal.

First, in healthy participants, robust cross-subject decoding (*AUC* = 0.77) was driven by gamma power at Fz and theta at Pz (Fig. 3a). Physiologically, this suggests that the neurotypical response to postural instability is mediated by rapid sensorimotor integration and error-monitoring processes. The model’s reliance on these high-frequency modulations indicates a neural signature that stands out from background resting rhythms, explaining the high score-space separation (*KS* = 0.44) and supporting relative spectral rebalancing as an invariant signature of cortical engagement.

Second, we observed a critical physiological shift in the stroke cohort. SHAP analysis (Fig. 3b) revealed a heavy reliance on alpha and delta bands. This shift suggests that stroke-affected brains may recruit slower, cognitively-demanding compensatory pathways to manage instability. From a machine learning perspective, these slower rhythms share greater spectral overlap with baseline cortical activity. This increased distributional overlap directly justifies the drop in Average Precision (*AP* = 0.21) and the reduced KS statistic (*KS* = 0.24), as the classifier struggles to isolate the instability event from the background spectral noise.

Third, the observed degradation under heterogeneity is consistent with the multiplicity of neuromuscular strategies adopted post-stroke. Stroke leads to adaptive and maladaptive changes in the cortex, altering connectivity between brain areas and the limb muscles (Kukkar et al., 2024). Under such altered neurophysiological conditions, the mapping from a COP anchor to a stereotyped EEG signature becomes less stable. Practically, while ranking ability (ROC-AUC) remains above chance, the increased score overlap and poorer calibration (higher Brier scores) imply that achieving comparable recall in clinical populations requires accepting a higher false-positive burden, thereby limiting threshold-based operation without further cohort-specific calibration.

## V Limitations and Next Steps

Rank-based labels should be interpreted as biomechanically anchored weak labels rather than definitive physiological ground truth. While SHAP provided essential interpretability, sensor-space decoding favors portability but sacrifices source specificity. Future work should explore cohort-aware probability calibration and the addition of minimal biomechanical context (e.g., sway magnitude descriptors) to better disambiguate control strategies during balance compensation.

## VI Conclusion

Biomechanically anchored EEG band-power features support interpretable single-event detection of fronto-central N1 *candidates* during continuous sway-referenced stance. Under strict subject-independent evaluation, neurotypical adults exhibited the strongest discrimination and probability reliability, whereas stroke participants and pooled cohorts showed reduced separation and miscalibration.

These findings indicate that population heterogeneity constrains deployable precision more than it abolishes discriminative signal, emphasizing the importance of evaluation frameworks that go beyond ROC-AUC and explicitly quantify operational reliability. The proposed evaluation framework provides a transparent reference point for future work incorporating cohort-aware calibration, biomechanical and neural context, or multi-modal coupling features to improve robust deployment.

## Data Availability

The data supporting the findings of this study are available from the corresponding author upon reasonable request, subject to institutional and ethical approvals.

## Acknowledgments and ethics

All participants provided written informed consent prior to participation. The study procedures were approved by the local Institutional Review Board in accordance with the Declaration of Helsinki (IRB: #STUDY00001590).

